# Translating Whole-Blood Bulk Transcriptomics into a Monocyte Single-Cell-Type Transcript Abundance Assay (Direct LS-TA Bioassay) for Active Tuberculosis

**DOI:** 10.64898/2026.12.21.26371190

**Authors:** Nelson LS Tang, Tsz-Ki Kwan, Michael L.H. Tang, Dan Huang, Xingyan Wang, Suk-Ling Ma, Mamie Hui, Christopher K.C. Lai, Grace C.Y. Lui, Paul K.S. Chan, David S.C. Hui, Kwong-Sak Leung

**Affiliations:** Department of Chemical Pathology, and Li Ka Shing Institute of Health Science, Faculty of Medicine, The Chinese University of Hong Kong, Hong Kong SAR, China; Cytomics Limited, Hong Kong Science Park, Hong Kong SAR, China; Hong Kong Branch of CAS Center for Excellence in Animal Evolution and Genetics and KIZ/CUHK Joint Laboratory of Bioresources and Molecular Research in Common Diseases, Hong Kong SAR, China; Functional Genomics and Biostatistical Computing Laboratory, CUHK Shenzhen Research Institute, Shenzhen, China; School of Arts and Humanities, Tung Wah College, Hong Kong SAR, China; Department of Microbiology, Faculty of Medicine, The Chinese University of Hong Kong, Hong Kong SAR, China; Department of Medicine & Therapeutics, Faculty of Medicine, The Chinese University of Hong Kong, Hong Kong SAR, China; Department of Computer Science and Engineering, Faculty of Engineering, The Chinese University of Hong Kong, Hong Kong SAR, China

## Abstract

Differentiating active pulmonary tuberculosis (TB) from other causes of fever is an important diagnostic challenge, as highlighted by the World Health Organization (WHO) ’s calls for host response biomarkers to control TB. However, conventional bulk transcriptomes of peripheral blood (PB) are limited by confounding from the highly variable cell counts of various cell-type present among individuals. No simple method is available to determine the gene expression of a single cell type of leukocyte in PB. This study evaluates the Direct Leukocyte Single Cell-Type Transcript Abundance (Direct LS-TA) assay to quantify monocyte-specific gene expression host responses directly in whole-blood samples without physical cell sorting.

Ratio-based marker (RBB) has been shown to represent monocyte gene expression when the numerator and denominator genes are selected from monocyte-informative genes which are transcripts predominantly produced only by monocytes in PB. Six bulk transcriptome datasets were used to reveal specific host response RBBs of monocytes in active TB patients. Diagnostic performance was assessed by receiver operating characteristic (ROC) curve analysis and a machine learning algorithm was used to compare the newly proposed monocyte gene-set with other published gene-sets.

RBBs in PB of a specified target gene as the numerator and *PSAP* gene as the denominator correlated with monocyte gene expression of the target gene in whole blood without separating the monocytes. Among these monocyte-informative target genes, *WARS1, CALHM6, ATF3,* and *CXCL10* were significantly activated only in active TB but not after viral infection (p < 0.001). ROC analysis using these RBBs achieved over 90% area under curve (AUC) for TB. The performance of our single-cell type gene expression RBBs was also comparable to the performance of 10 previously reported gene-sets.

Direct Monocyte LS-TA provides a robust, cell-sorting-free host-response bioassay for active TB directly from whole blood. This RBB approach not only provides a highly informative small gene-set that represents the host response specific to a single cell-type (monocytes), the assay could also be rapidly performed on commonly available qPCR machines at low cost to provide a quick triage for acute febrile illness.

## **1.** Introduction

### Difficulties in measuring transcript abundance of a single cell-type in hospital laboratory

Blood samples are cell-mixture samples composed of various leukocyte populations (cell types), such as neutrophils, lymphocytes, and monocytes. Quantification of gene expression in blood sample, also known as bulk transcriptome, represents a summation of transcripts produced by all these cell-types which is affected by both proportional cell counts of various cell types and transcripts expressed by each cell type. While proportional cell counts are reported in complete blood count (CBC) by routine hematology analyzers in hospitals, gene expression of a single cell-type representing the ideal biomarker of a functional bioassay of a particular leukocyte population (for example monocytes) is difficult to measure in hospital laboratories. Because monocyte-specific gene expression cannot be directly quantified in a cell-mixture sample of peripheral blood (bulk transcriptome), the traditional gold-standard method measures transcript abundance after isolation of monocytes via cell sorting. This labour-intensive cell-sorting procedure makes wide clinical use impossible. More recently, single-cell RNA-sequencing (scRNA-seq) has also made it possible to obtain gene expression information of single cells. scRNA-seq generates gene expression data for every single cell using expensive equipment and reagents. However, due to the high cost, this technique is generally only used in research. Therefore, an alternative approach is required to make this single cell-type bioassay suitable for clinical applications on a large scale. Direct Leukocyte Single cell-type Transcript Abundance (Direct LS-TA) assay reported recently may be a solution to the problem and enable a quantitative PCR (qPCR) or digital PCR (dPCR) assay to obtain gene expression of monocytes using a blood sample without cell-sorting [1–4].

### Active pulmonary tuberculosis (TB) as a cause of febrile illness

Fever is a common clinical symptom. However, there are many causes of fever, and important clinical diagnoses can be broadly divided into several broad categories: (1) bacterial infections, such as pneumonia or other infections caused by bacteria such as staphylococcus, streptococcus, meliodosis, or haemophilus; (2) viral infections caused by influenza virus, respiratory syncytial virus (RSV), etc.; (3) TB, such as active TB, but excluding latent tuberculosis (Latent TB) infection; and (4) autoimmune diseases, such as systemic lupus erythematosus (SLE). Among these four major types of causes of fever, bacterial infections and TB are of particular clinical significance, and they require immediate targeted treatment or isolation of patients. As for TB, it is necessary to isolate the patients (to avoid infecting others) and administer prescribed anti-tuberculosis drugs as early as possible. Therefore, if there are biomarkers that can differentiate these two major groups, it will play a very important role in clinical differentiation of emergency cases and triage of patients.

### Limitations of existing assays for active TB

Various leukocyte cell-types in peripheral blood respond differently to different diseases. Although they all cause fever symptoms, their cellular responses differ by pathogen or aetiology. While there are many clinical markers and symptoms (which are commonly used by doctors) that can help to differentiate the causes of fever, it is helpful for the work of doctors if in addition to clinical symptoms, there are assays for symptom identification or differentiation so as to differentiate patients according to the major types of etiologies. Existing assays, including those on various serum proteins (e.g., CRP complements), inflammatory response proteins such as cytokines, CBC, erythrocyte sedimentation rate (ESR) and the like, are not specific markers, and the final clinical judgment and differentiation still require the experience of doctors to make the decision. At the same time, these existing clinical tests basically do not pay attention to genetic changes or functional indications of various component leukocyte cell-types in the peripheral blood. For example, various serum tests actually only use the serum that is kept after all the leukocytes are directly separated and discarded. The blood routine test only focuses on the cell counts or proportional cell counts of various leukocyte cell-types in peripheral blood and cannot reflect any change in function of the various leukocyte cell-types.

Tuberculin test and Quantiferon assay are based on the interferon gamma host response as a biomarker for active TB. However, both are limited by the requirement of overnight treatment or incubation on the patient’s skin to read the results. A faster and direct host-response blood assay for active TB is still lacking.

### Bulk transcriptome analysis in whole blood samples of TB patients gave mixed results

Various research groups tried to study the host response by bulk transcriptomics using methods to detect many genes on a large scale (e.g., microarray, qPCR, RNA-seq, and dPCR) for various diseases, including TB [5–7]. However, methods that have been used so far are solely focused on identifying differentially expressed genes (DEGs), using various statistics or machine learning algorithms to analyze the differences in bulk expression profiles of all hematological cell-types measured together. Typically, this resulted in a very long list of DEGs. These DEGs are then sorted by their effect sizes, and genes showing the largest differences were then used as biomarkers [8–12]. The list of DEGs ranged from dozens to hundreds of genes. As the number of DEGs increases, technical demands also increase and the feasibility of clinical use becomes limited. In some examples, these tests also require the use of special or expensive equipment [13–15]. A recent trend is to use a small gene set (3 to 4 genes) as biomarker which has been shown to be as powerful as (sometimes even better) a lengthy list of DEGs for clinical testing [16–19]. For example, in detection of interferon response due to viral infection or interferonopathy, we and other showed than 2 or 3 genes surpassed that traditional interferon score (typically involving more than 6 genes) [2,20].

### Single cell-type blood RNA host response test

We recently established a new rapid assay, Direct LS-TA, in PB to determine single cell-type gene expression for monocytes. It has been applied to differentiate viral infection, bacterial infection and Kawasaki disease [1–4]

In the present study, a list of monocyte-informative genes that can be used by the Direct LS-TA Assay was derived, and useful target genes and reference genes were subsequently determined, and then transcript abundance of the monocyte cell-type was directly determined in whole blood. *PSAP* was identified as a monocyte-informative reference gene; therefore, target-gene expression specific to monocytes can be obtained directly from whole blood (WB) or peripheral blood mononuclear cell (PBMC) samples, thereby omitting cumbersome cell-isolation steps. The ratios of gene expression abundances of these target genes to those of reference gene are good biomarkers, and can be used to differentiate major categories of febrile illness. In addition, multiple of median of a normal control group (multiple of median, MoM) is used here as a region for group classification and differentiation by biomarkers. The MoM used in the present study addresses the problem that values generated by different assay platforms (such as various microarrays or RNA-seq) could not previously be converted to one another, so MoM-based grouping, differentiation regions, and intervals can be implemented across different assay platforms.

Specifically, we report that the Direct Monocyte LS-TA of the target gene *WARS1*, measured directly in WB, was significantly increased in patients with active TB across six independent datasets, and performed better than other additional monocyte-informative target genes. The results support the application of Direct LS-TA assay for triage fever patients who are likely having active TB without the need of isolation of monocytes, and therefore this technology can be widely applied in clinical tests.

## 2. Materials and Methods

### 2.1 Principle of the Direct Monocyte LS-TA assay

PB is composed of various leukocyte cell-types, including neutrophils, lymphocytes and monocytes, which are present in different cell count proportions. Bulk gene expression in cell-mixture samples, such as WB samples and PBMC samples are determined by both proportional cell counts of various cell-types and gene expression levels of each individual cell-types. By simply measuring the bulk expression levels in PB, it provides no information of gene expression of a single cell-type. Throughout this work, transcript abundance (TA) refers to the gene expression level obtained by detecting a sample, and a transcript refers to a product from gene transcription, typically messenger RNA copies.

Recently, we developed a new biomarker to estimate monocyte single cell-type gene expression level by using a simple ratio of 2 specially selected genes, both are measured directly in PB without the need for monocyte isolation [2,3]. Direct LS-TA assay is aimed at assessing the average gene expression of monocytes directly from a cell-mixture sample and without the need to isolate and purify that cell-type. Its calculation requires the use of two different monocyte-informative genes, namely monocyte-informative target genes as the numerator and monocyte-informative reference genes as the denominator. This creates a new blood ratio-based biomarker (RBB).

Monocyte-informative genes (both the numerator and denominator of the ratio) are defined as genes having a majority (≥50%) of their transcript in a cell-mixture sample (e.g. PBMC) that are produced solely by monocytes (Supplementary method). Monocyte-informative target genes are further selected from these monocyte-informative genes, as they may be involved in target pathways, differentially expressed between healthy subjects and patients, or co-expressed with other target genes. In contrast, monocyte-informative reference genes are monocyte-informative genes that are relatively stable between individuals (as measured by between-individual variance). Commonly used housekeeping (HK) genes cannot be used here (e.g. *GAPDH, ACTB*) because these HK genes are not monocyte-informative genes. In the present study, *PSAP* was used as the monocyte-informative reference gene, which has been validated in previous reports [2–4].

As both the target gene and the reference gene are produced predominantly by monocytes, the ratio (relative abundance) of the monocyte-informative target gene to the monocyte-informative reference gene measured directly in PB can be used as a single cell-type biomarker specifically for monocytes, e.g., as an estimate of the expression of the target gene in isolated monocytes. As a result, the difficult step of isolating the cell-type of interest is avoided.

We used public datasets containing results of TA in isolated monocytes (as the gold standard) and TA of PB sampled from the same individual, which allowed the validation of the Direct LS-TA results. Because experiments performed with different detection assays would yield results in different units, we further expressed all Direct Monocyte LS-TA values as multiples of the median of the normal control group (MoM), allowing comparison across assay platforms.

RBB of candidate target genes of monocytes that can be measured directly by the Direct LS-TA method in PB was listed in previous publications [1–3]. The present study determined which RBB were useful as the host-response biomarkers in the differentiation of active TB.

### 2.2 Gene expression datasets

For the differentiation of active TB, the WB datasets in the public domain were used, as shown in Table 1. One of them was used as the discovery dataset. The remaining were used as validation datasets. All datasets used are log2-transformed.

**Table 1:** Gene expression datasets used for the differentiation of active TB.

| Dataset accession number (platform) | Grouping of samples and number of samples | Type of blood sample | References |
|---|---|---|---|
|  | **Discovery dataset** |  |  |
| GSE42834 (Illumina microarray) | Active TB group: 40<br>Control group: 118 | WB | [21] |
|  | **Validation datasets** |  |  |
| GSE83456 (Illumina microarray) | Active TB group: 45<br>Control group: 61 | WB | [6] |
| GSE107994 (RNA-seq) | Active TB group: 53<br>Control group: 50 | WB | [22] |
| GSE157657 (RNA-seq) | Active TB group: 43<br>Control group: 38 | WB | [23] |
| GSE114192 (RNA-seq) | Active TB group: 46<br>Control group: 35 | WB | [24] |
| GSE89403 (RNA-seq) | Active TB group: 91<br>Control group: 21 | WB | [25] |

To remove shared biomarkers with viral infection, we used the GSE111368 dataset [26] to identify Direct LS-TA biomarkers induced by viral infection.

### 2.3 Obtaining the RBB biomarker results from datasets as Direct Monocyte LS-TA results of monocyte gene expression

The ratio of monocyte-informative target genes to *PSAP* (monocyte-informative reference gene) are the Direct monocyte LS-TA results for that target gene. It is because the gene expression results had been log-transformed. Therefore, it can be easily derived from a public dataset by subtracting the *PSAP* gene expression from the target gene expression.

For example, we want to obtain the gene expression of *WARS1* in monocytes. *WARS1* is a monocyte-informative gene. So we can apply the Direct LS-TA method using the RBB of TA of *WARS1* / TA of *PSAP* (both quantified in PB) as a proxy for *WARS1* monocyte expression.

“Direct Monocyte LS-TA” of *WARS1* = (TA of *WARS1* in PB) / (TA of *PSAP* in PB)

This RBB correlates with *WARS1* expression in isolated monocytes.

As the TA of the two specified monocyte-informative genes had been log-transformed in the datasets, log(*WARS1*) minus log(*PSAP*) was also equal to log Direct LS-TA RBB, and may be expressed as follows:

log(“Direct Monocyte LS-TA” of *WARS1*) = log(*WARS1* in WB) – log(*PSAP* in WB)

In previous studies, the performance of such RBB as a proxy for gene expression in isolated monocytes has been assessed by the correlation between this parameter and the expression of the target gene in isolated monocyte samples taken from the same individual[2,3]. Only monocytes-informative genes with determining coefficient, abbreviated as r² greater than 0.5 were further analysed here. These genes include *WARS1, CALHM6, OAS1, ATF3*, etc. (Figure 1 and 2).

**Figure 1.**
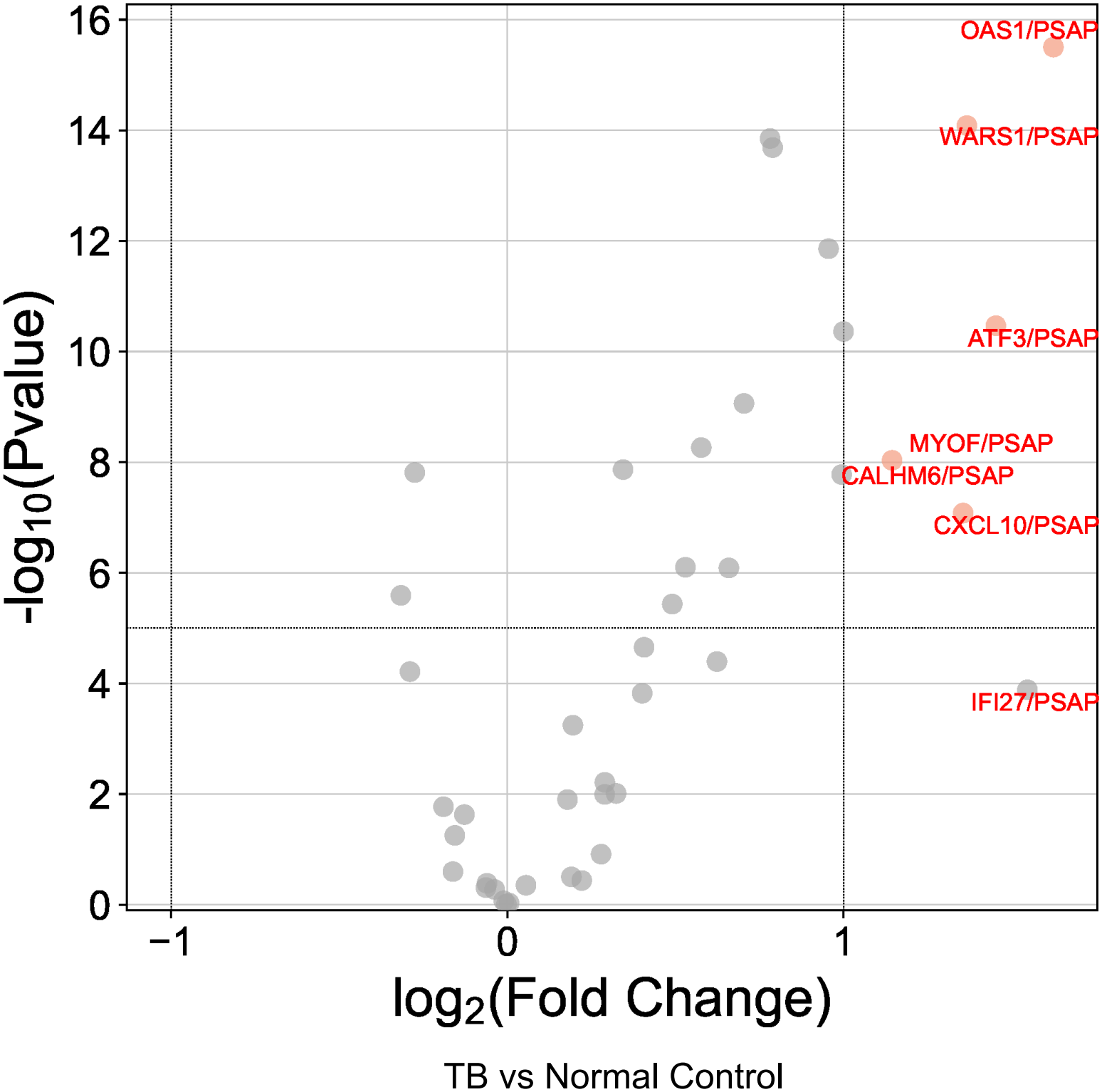
Volcano plot of activated RBP of monocyte-informative target genes in active TB infection from Discovery Dataset, GSE42834. Seven RBBs are labelled and are activated in TB patients, including *OAS1/PSAP, WARS1/PSAP. ATF3/PSAP, CXCL10/PSAP* and *IFI27/PSAP*.

**Figure 2.**
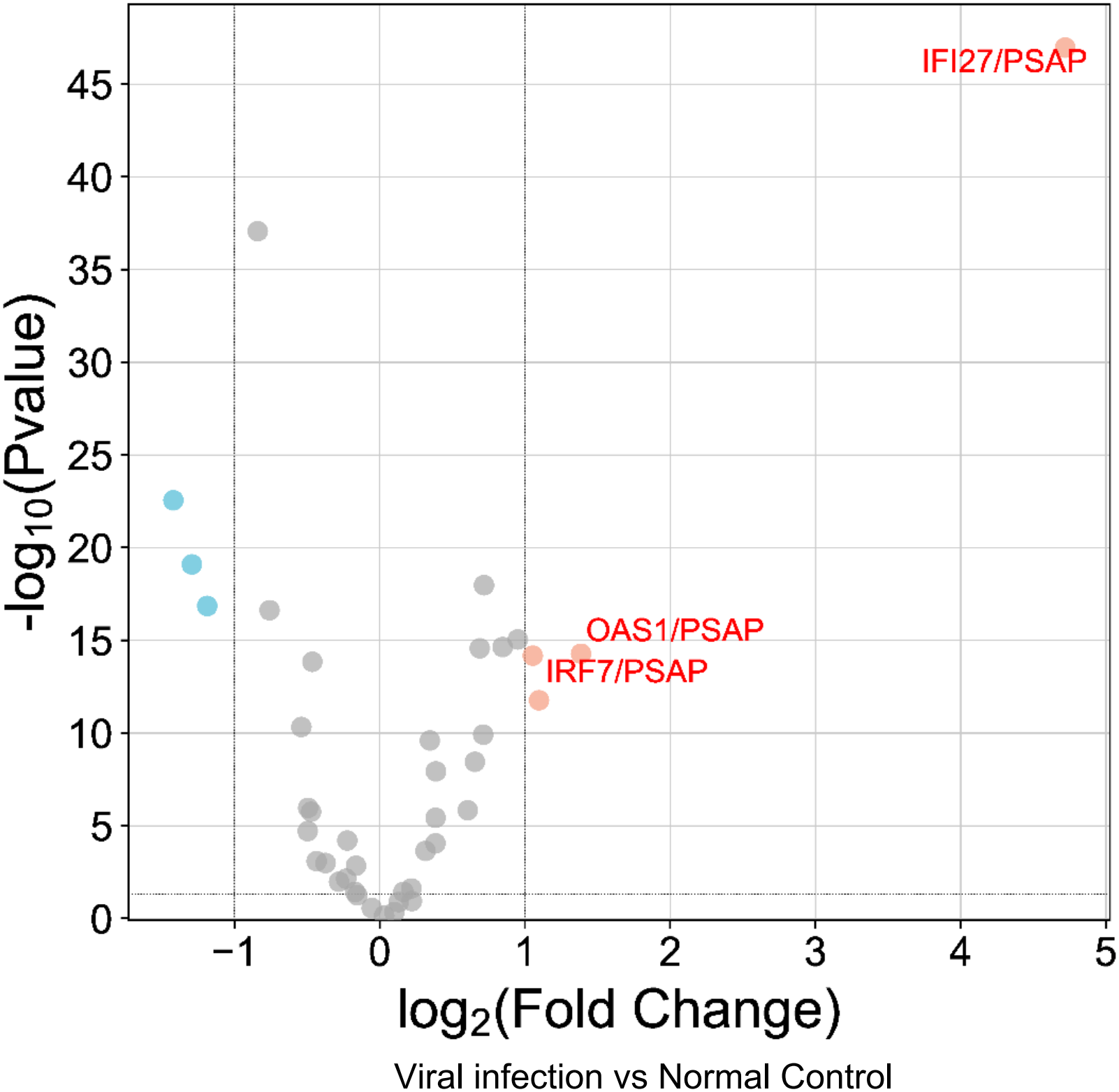
Volcano plot of differential expression Direct LS-TA RBB in viral infection patients. It was found that RBBs of these target genes were also significantly activated in viral infection: *IFI27/PSAP*, *OAS1/PSAP* and *IRF7/PSAP*. So they were not further analysed here as they were not specific biomarkers for TB.

### 2.4 Normalization by multiple of median (MoM)

Additionally, since experiments performed with different detection assays would yield results in different units, a method was needed to normalize the results across various datasets obtained from various detection methods. The MoM of a normal control group (MoM of a reference group) was a commonly used normalization method. In this study, the Direct Monocyte LS-TA determined from the data of the normal control group was used to define the median of control group of the “Direct Monocyte LS-TA”. Results for all individuals (including the diseased and control groups) were then converted to MoM of the control group. MoM was often used for detection methods that had not been standardized through large-scale assays, for example, prenatal biochemical screening [27], and may be used in cytokine assays for determining the risk of adverse outcomes after SARS-CoV infection [28]. The advantage of using MoM was that it may remove the limitation between datasets due to different detection units among various laboratories, so that comparison may be performed on the results obtained by different detection protocols.

In practice, the log (“Direct Monocyte LS-TA” of a target gene) (i.e., the log (the ratio of target gene/*PSAP*)) was calculated for the samples in the normal control group, the median of which was taken and then subtracted from log(“Direct Monocyte LS-TA” of the target gene) of all the samples to obtain the MoM of log-transformed “Direct Monocyte LS-TA” of that target gene for each sample. The advantage of using the MoM was that the median of the normal control group was adjusted to zero, which facilitated the comparison of changes in gene expression in disease groups in different datasets.

### 2.5 Statistical analysis

The differences between the active TB group and the control group were calculated by the t-test or Wilcoxon test. Furthermore, receiver operating characteristic curve (ROC) analysis was applied to determine the discrimination ability of “Direct Monocyte LS-TA” of the target genes for the patients with active pulmonary tuberculosis. When the area under the curve (AUC) exceeded 0.8, it indicated that the differentiation scheme had a good discrimination ability. Machine learning classification algorithms Navie Bayesian was performed on WEKA software[29].

## 3. Results

### 3.1 Demonstration of correlation between Direct LS-TA RBB of *WARS1/PSAP* in PB and *WARS1* expression in purified monocytes

For the target gene *WARS1* used in the following experiments, its expression in monocytes was higher than PB samples by 2.5 folds, thus fulfilling the X50 criteria required for monocyte informative genes. The coefficient of determination (r²) between the Direct Monocyte LS-TA biomarker (*WARS1/PSAP*) measured directly from PB samples and the gold standard (expression level of *WARS1* in isolated and purified monocytes) was 0.81 (Supp. Figure 2). This supports the use of *WARS1/PSAP* as a proxy for monocyte *WARS1* expression in PB samples. Similar evaluations for other genes have been done previously [2,3], and they are not repeated here. In short, *CALHM6* and *ATF3* also fulfilled the criteria of monocyte-informative genes among ∼50 other genes.

### 3.2 Gene expression markers of monocytes obtained directly from whole blood samples enabled the differentiation of active pulmonary tuberculosis

A volcano plot was used to identify differentially expressed Direct LS-TA RBBs in active TB patients. In Figure 1, the top differentially expressed Direct LS-TA RBB is *OAS1/PSAP*. Other statistically significant Direct LS-TA RBBs included target genes of *WARS1, ATF3, MYOF, CALHM6, CXCL10* and *IFI27*. The RBBs of these genes to *PSAP* were at least 2-fold higher in active TB patients than in controls (Figure 1).

As it is known that viral infection also activates type I interferon-stimulated genes (e.g. by interferon alpha) which are partially overlapped with type II interferon-stimulated genes (by interferon gamma) in active TB, monocyte Direct LS-TA RBBs were also evaluated in a viral infection dataset GSE111368 (Figure 2) to screen-out those interferon-stimulated gene that are not specific for TB (i.e. also stimulated after viral infection).

The activation of target genes by TB was expressed as MoM of the log (Direct Monocyte LS-TA). Figure 3 showed the activation of *WARS1* in monocytes and MoM of the Direct LS-TA RBB, *WARS1/PSAP* was shown on the Y axis. In the discovery dataset GSE42834, differences between the active pulmonary tuberculosis (TB) group and the control group were highly significant (Wilcoxon test, p-value < 2 × 10^-16). Then, other datasets were used for replication. As shown in Figure 3, there were statistically significant differences (Wilcoxon test, all p-values < 0.001) in the gene expression of monocytes between the control group and the active pulmonary tuberculosis group across all five other datasets, confirming the direct monocyte LS-TA of the *WARS1* gene was significantly increased in patients with active TB.

**Figure 3.**
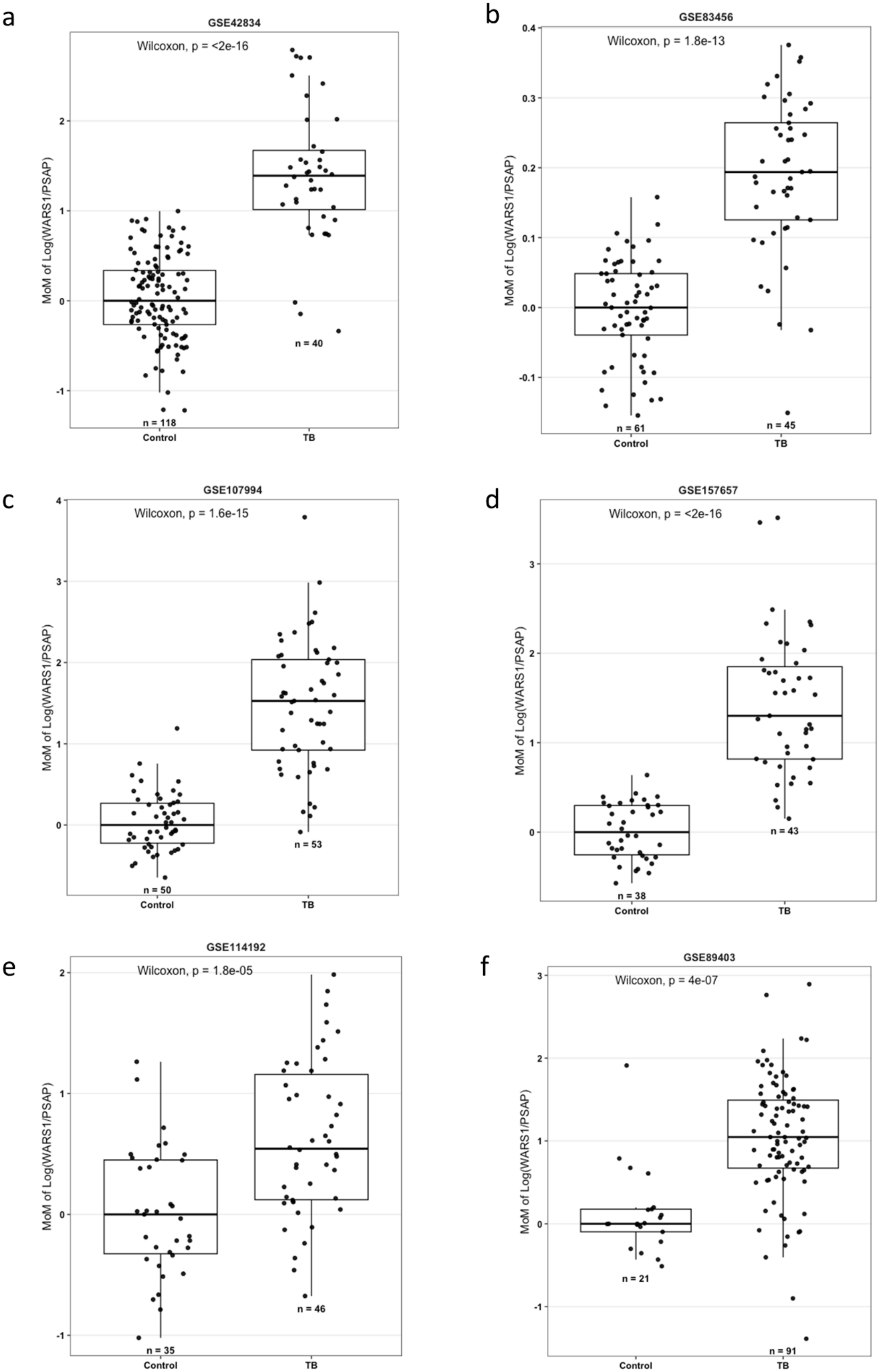
Analysis of the MoM of the Direct LS-TA , *WARS1/PSAP,* in the control group and the active TB group in datasets: (a)GSE42834, (b) GSE83456, (c) GSE107994, (d) GSE157657, (e) GSE114192 and (f) GSE89403. In each dataset, the numbers above the X-axis (n= …) represent the number of people in the control group and the active TB group, respectively. The MoM results on the Y-axis are log2-transformed, and therefore, each unit on the Y-axis represents approximately a 2-fold difference. For example, in dataset GSE42834(a), the median difference on the Y-axis is about 1, meaning *WARS1* expression in patients with “Direct Monocyte LS-TA” is about 2 times higher than in normal individuals.

### 3.3 Additional monocyte informative target genes were also able to differentiate active TB

Additional monocyte-informative target genes whose expression is affected by active TB were then examined, including *CALHM6, ATF3* and *CXCL10* which showed increased gene expression (Fig. 1 and Supp Figure 3-5). These target genes may be supplementary to *WARS1/PSAP* in differentiating patients with active TB.

In Supplementary Figures 3-5, Direct Monocyte LS-TA RBBs of these 3 genes were calculated using *PSAP* as the denominator (monocyte-informative reference gene). For each gene, the difference in the MoM of Direct Monocyte LS-TA was shown between the control group and the active TB group by box plots. Gene expression of these target genes in monocytes differed significantly between the control and active TB groups (Wilcoxon test; all p-values <10^-3).

Next, we applied ROC analysis to assess the discriminative ability of Direct Monocyte LS-TA RBB of *WARS1* in patients with active TB. As shown in Fig.4, most AUC were greater than 0.8, indicating that Direct Monocyte LS-TA RBB of *WARS1* has high discriminative ability for active TB. *WARS1/PSAP* performed better than other RBBs (*CALHM6/PSAP* and *ATF3/PSAP*) in 4 out of 6 datasets.

**Figure 4.**
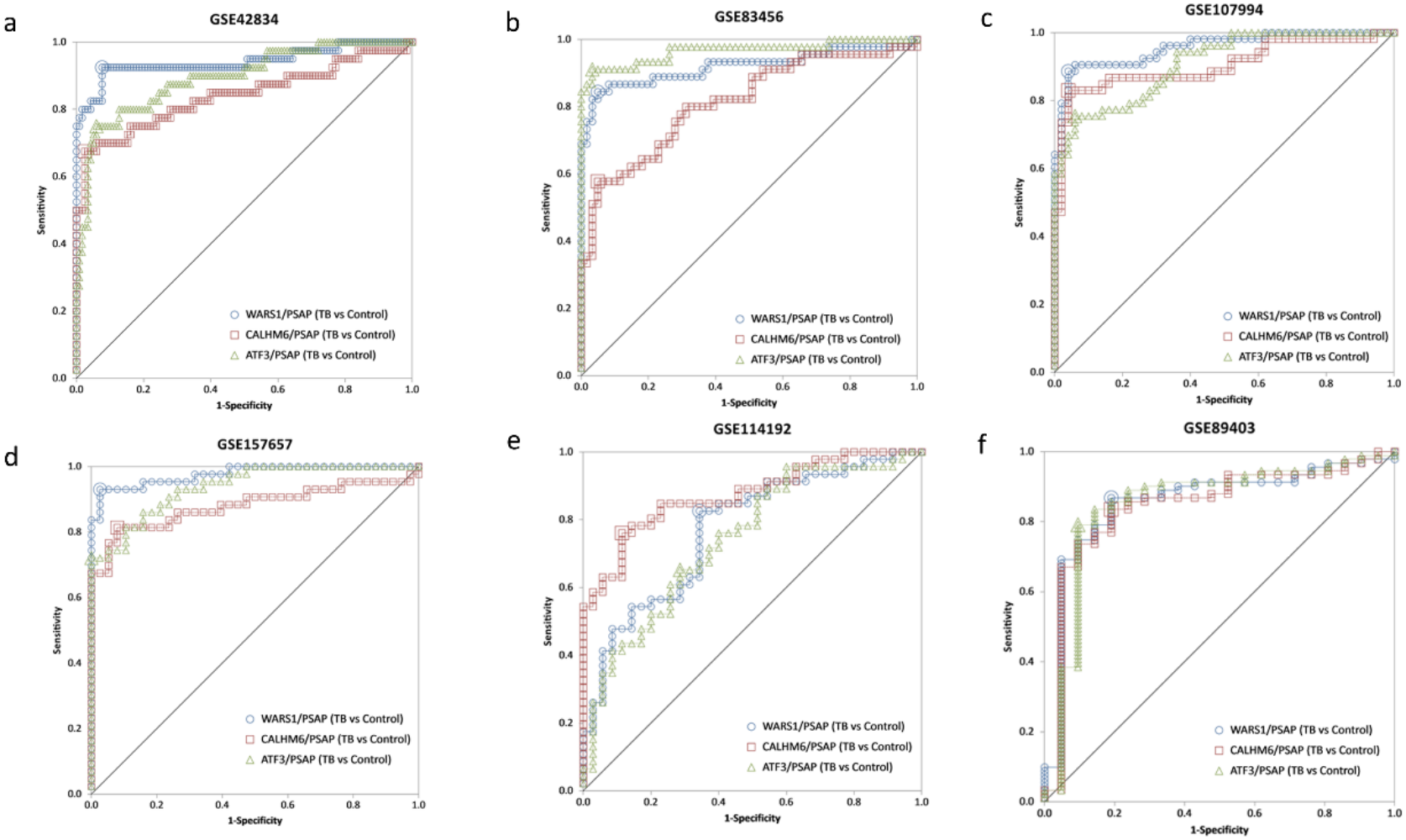
ROC curve of Direct Monocyte LS-TA RBB in datasets: (a)GSE42834, (b) GSE83456, (c) GSE107994, (d) GSE157657, (e) GSE114192 and (f) GSE89403.

**Figure 5.**
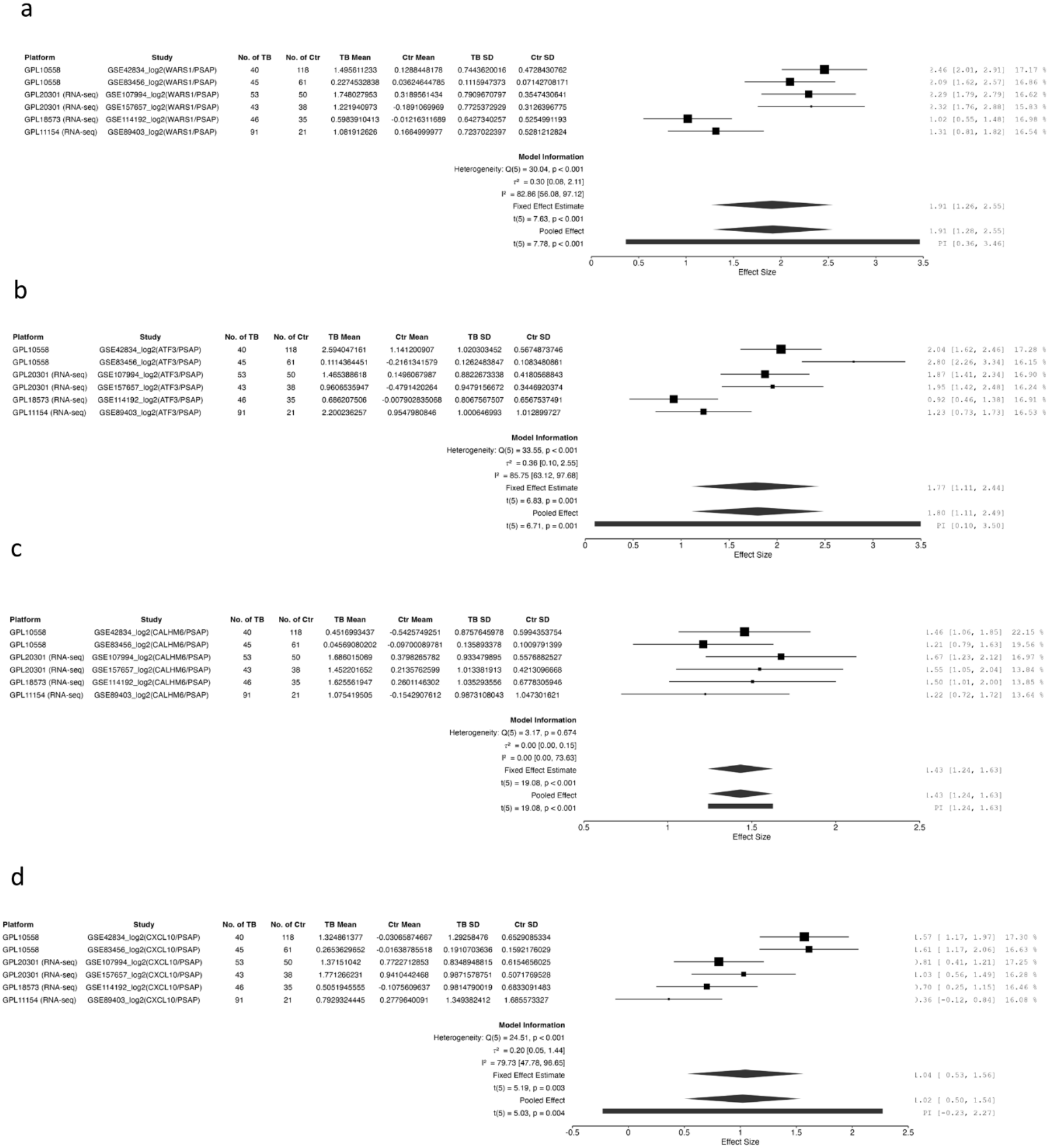
Meta-analysis of (a) *WARS1/PSAP*, (b) *ATF3/PSAP*, (c) *CALHM6/PSAP* and (d) *CXCL10/PSAP* in six datasets used in this study.

Meta-analysis was also performed for the various RBBs. Figure 5 showed the results of fixed-effect meta-analyses of Direct LS-TA RBBs of 4 candidate monocyte biomarker genes (*WARS1, CALHM6, CXCL10* and *ATF3*). All showed significant activation in all six datasets among active TB patients, while *WARS1/PSAP* showed the largest effect size.

In order to compare the performance of Direct LS-TA with other reported TB host response biomarker gene-sets, ten other biomarker sets were used in the comparison (Figure 6). These biomarker gene sets were chosen because they included 6 or fewer genes. As discussed in the introduction, larger gene-set is not of particular interest here. All gene sets except two (Suliman_4 and Lee_4) have highly comparable good performance in detecting active TB. AUC and sensitivity were as high as over 90% in most of the datasets. Interestingly, the two Direct LSTA gene sets selected for comparison (Direct LS-TA_3: three target genes (*WARS1, CALHM6, ATF3)* of monocyte, or Direct LS-TA_2: combining one target gene (*WARS1*) in monocyte and one target gene (*FCGR1A*) in granulocyte) provided the same diagnostic performance with other good gene sets.

**Figure 6.**
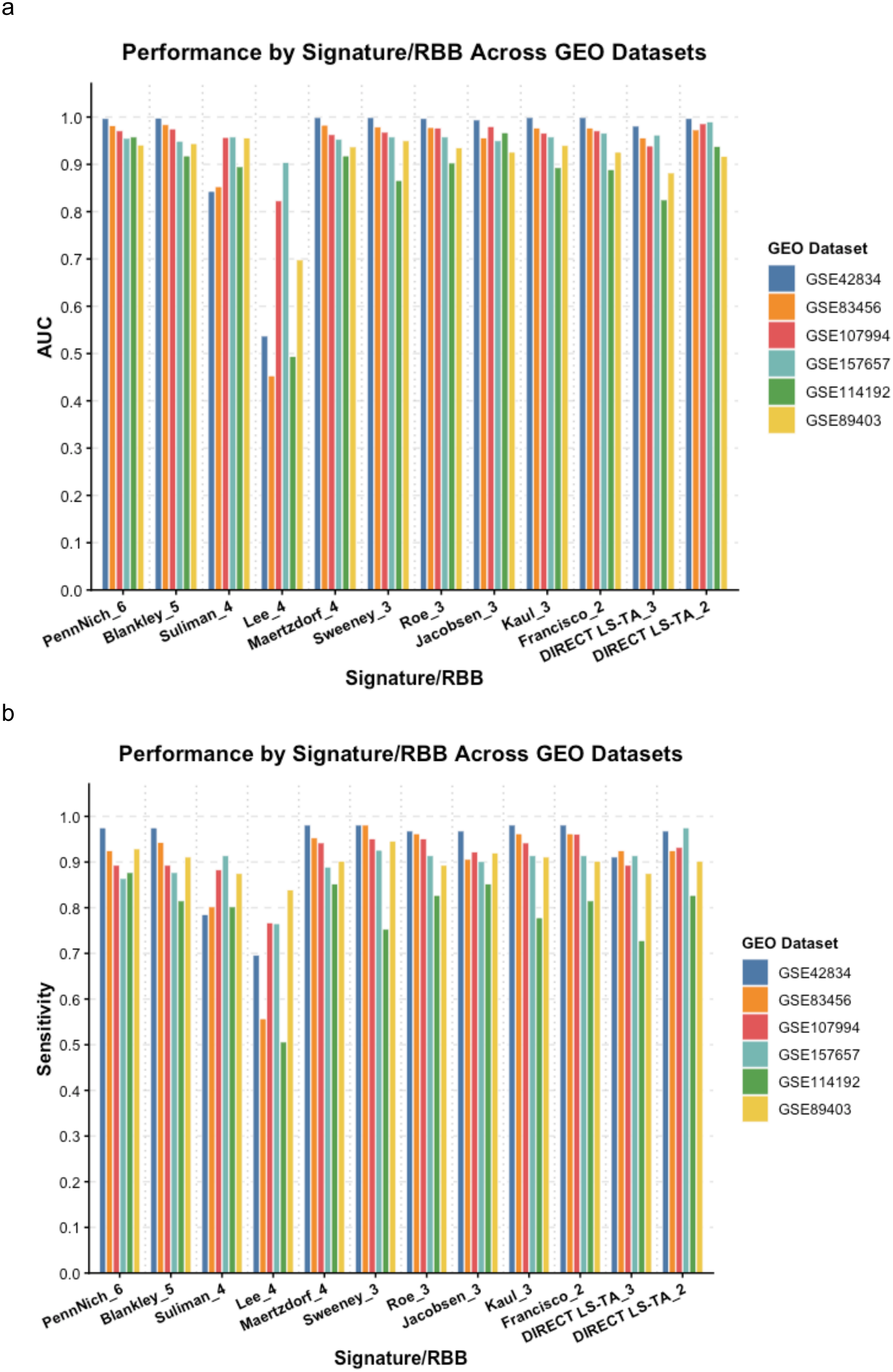
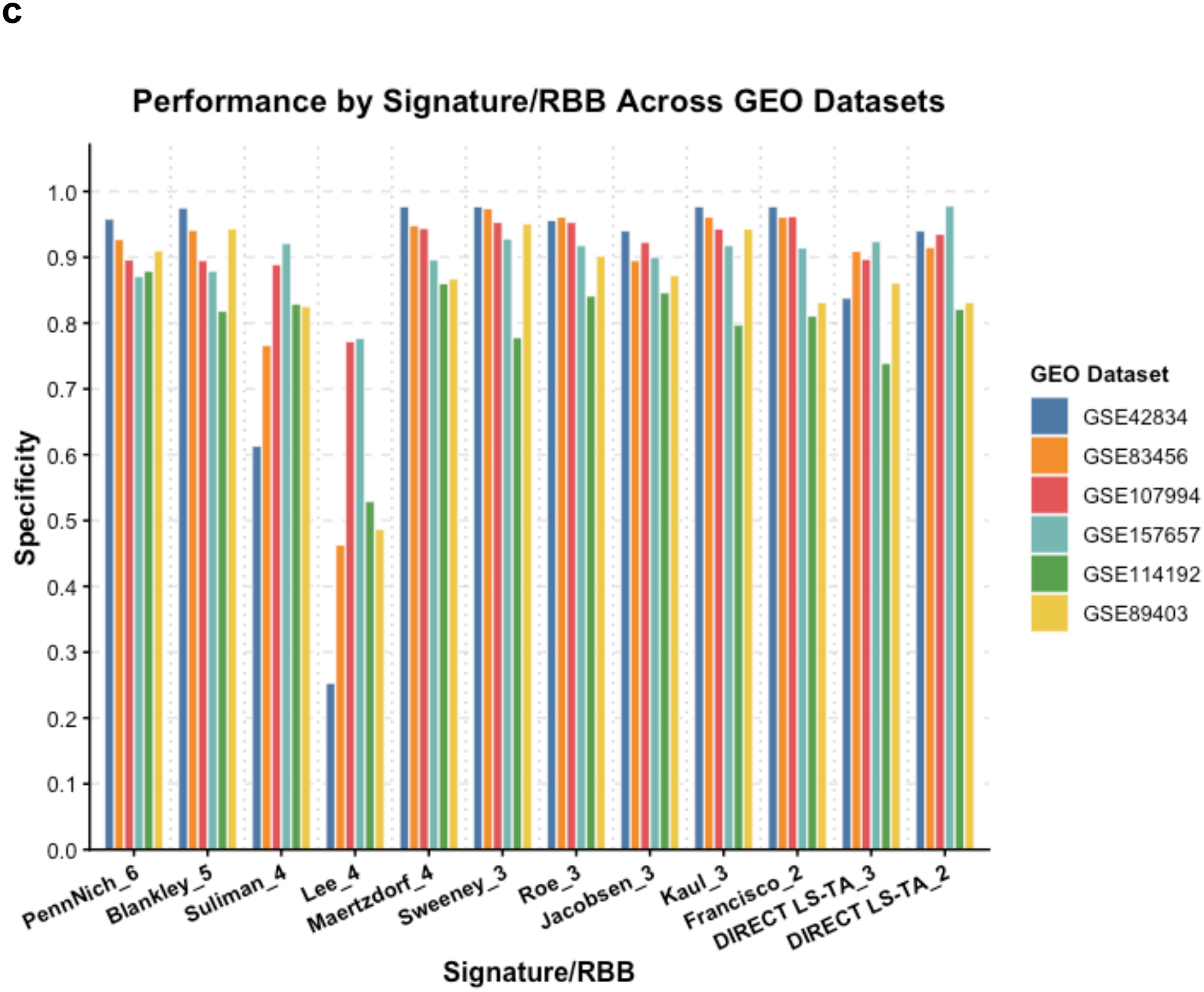
Evaluation of machine learning algorithm Naïve Bayes on the performance (a)AUC, (b) sensitivity and (c) specificity of RBBs and other gene signatures in TB datasets. <u>PennNich_6: Penn-Nicholson et al [30]; Blankley_5:Blankley et al[31]; Suliman_4:Suliman et al[32]; Lee_4: Lee et al[33]; Maertzdorf_4: Maertzdorf et al [34]; Sweeney_3: Sweeney et al[35]; Roe_3: Roe et al[36]; Jacobsen_3: Jacobsen et al[37]; Kaul_3: Kaul et al [38]; Francisco_2: Francisco et al[39]: DIRECT LS-TA_3: *WARS1/PSAP* +*CALHM6/PSAP* + *ATF3/PSAP*; DIRECT LS-TA_2: *WARS1/PSAP* + *FCGR1A/SRGN.* The genes used in each gene signature are listed in Suppl. Table 1</u>.

## 4. Discussion

The gene expression level of a single cell-type in PB represents a functional bioassay of that cell type in response to pathogens (example: monocytes in this study). They should be very promising and highly informative biomarkers. However, existing technology do not support a straight-forward measurement of single cell-type gene expression in cell-mixture samples. The traditional gold-standard method requires isolating the cell type of interest before measuring gene expression. As the isolation procedure is labour-intensive, it is not suitable for routine clinical use. Besides, scRNA-seq, which measures gene expression data for every individual cells in PB, is generally only used in research and is too expensive for clinical applications. In previous studies, we have shown that RBB using *PSAP* as the denominator (monocyte-informative reference gene) supports quantification of target gene expression on monocytes based on the Direct Monocyte LS-TA assay [2–4], and therefore allowing the expression of target genes specific for one leukocyte cell-type (e.g. monocytes) to be obtained directly from WB or PBMC samples. This approach omits cumbersome cell-isolation steps, enabling broader clinical application.

The RBBs used by the Direct Monocyte LS-TA assay is different from other gene expression biomarkers previously developed for PB samples using statistical analysis methods of DEGs. The expression of each gene is statistically analyzed one by one, and then genes with the greatest expression difference between different groups is identified as the DEG biomarkers. The DEG method completely ignores the confounding factor of the cell counts of various cell cell-types and their variations in different diseases. Therefore, variations in these factors will weaken the effectiveness of DEG biomarkers in differentiating diseases. Due to this confounding factor, many DEG biomarkers failed to replicate in subsequent studies, and they may either represent false positives or be due to changes in the cell counts of various leukocyte cell-types by the disease which were not accounted for during analysis. As many genes are expressed by more than one leukocyte cell-type, changes in the cell counts in PB alone can lead to changes in total expression of many genes in whole blood. This is particularly relevant to studies of active TB, in which neutrophil counts and the neutrophil-to-lymphocyte ratio often change and confound changes in gene expression due to interferon stimulation in active TB [5].

Other methodologies tried to address this problem by focusing on the subject of cell counts estimation in cell-mixture samples. Several mathematical deconvolution methods have been developed[40–42]. Although these methods resolve the proportional cell counts for various cell-types, they do not directly derive the expression levels of individual genes for a single cell-type of interest. Another disadvantage is that these methods require whole genome expression profiles and are therefore applicable only to whole-genome transcriptome platforms (e.g., microarray and RNA-seq). These platforms are also widely used in research, but they are clearly not feasible for routine clinical triage of febrile patients. Therefore, a new simple and rapid method for analyzing peripheral blood is needed.

In contrast, the Direct LS-TA assay presented in this study measures gene expression in a single cell-type and can be directly determined in PB. This new biomarker results from changes in the gene expression of monocytes, and therefore, is not affected by changes in the proportional counts of monocytes or other cell-types. The observation that RBBs of *WARS1*, *CALHM6, ATF3* and *CXCL10* were increased in TB represents activation of these genes in monocytes caused by the infection.

Monocytes were chosen as the cell cell-type of interest for a reason. *Mycobacterium tuberculosis* is an intracellular pathogen that resides and replicates within cells of the monocyte–macrophage lineage, the monocyte cell-type is expected to be the compartment in which the host response to the organism is most directly registered, and the results presented here are consistent with this expectation. The target genes identified here are biologically plausible and related to the host response with interferon activation (particularly interferon gamma, interferon-γ). *WARS1* encodes tryptophanyl-tRNA synthetase, a well-described interferon-γ inducible gene, and interferon-γ is central to the host response in active TB; the Direct monocyte LS-TA of *WARS1* was significantly increased in patients with active TB across all PB datasets examined. *CALHM6, ATF3* and *CXCL10* are likewise genes associated with the activated monocytes. The Direct LS-TA assay can readily monitor the activation of these genes in monocytes in PB samples without the requirement of prior monocyte isolation.

Unlike scRNA-seq, which sequences every individual cell to measure transcript abundance, the Direct LS-TA assay assesses the average gene expression of all monocytes present in a PB sample. This is achieved by first identifying and deriving the RBBs from a pair of cell-type-informative genes. Cell-type informative genes are those genes that have their RNA transcript predominantly produced by a single cell type in PB. Mathematically, these are genes in which at least 50% of the total transcript in the cell mixture sample is contributed by the specified cell type. These genes have substantially higher expression in purified monocytes than in PB samples. This fold difference depends on cell proportions of the cell-type of interest and is denoted by “X50” (the degree of higher expression required for a gene to fulfil the above 50% contribution definition). The X50 value is 2.5 folds for monocytes as described in previous publications [2,3]. Two kinds of cell-type informative genes are used, namely a cell-type informative target gene and a cell-type informative reference gene, the latter showing the least extent of biological variation. The ratio of the informative target TA to the reference gene TA (*PSAP*), measured in PB, is the Direct LS-TA RBB which represents target-gene expression in monocytes.

A recent trend in host response gene biomarker research is to identify the minimal gene-set with high discriminative performance from a lengthy list of DEGs for clinical application. However, many of these schemes using a small number of genes are based on the use of interferon-stimulated genes (ISGs), since viral infection also activates ISGs (e.g., *ISG15, OAS1, IFI27, IFI44L, IFIT1* and *IFITM3*). They are good biomarkers for differentiation of viral from bacterial infection. However, they cannot be used to differentiate active TB. Identification of preferential TB-activated ISGs are required. Here we address this problem by singling out Direct monocyte LS-TA RBBs that respond specifically to TB. We first identified those Direct LS-TA RBBs that are activated by TB. Then filtered out those that were also activated by viral infection. The remaining four RBBs are preferentially activated in monocytes by TB. The simple RBB can be measured in a rapid qPCR or dPCR assay. Results would be available in 3 hours which enable rapid triage of febrile patients.

The use of MoM is a further practical advantage of this scheme. The MoM used in the present study solves the problem that values generated by different assay platforms (such as various microarrays or RNA-seq) cannot be compared with each other in the past. The use of MoM effectively solves the problem of exchange of results between assay platforms, and the MoM grouping differentiation regions and intervals can therefore be implemented across different assay platforms. This is why the same differentiating regions could be applied to six independent whole blood datasets generated on different platforms and by different laboratories.

In order for comparisons to be carried out on the 6 TB datasets, the original reported parameters and coefficients from each original paper cannot be used as the datasets are generated from different analysis platforms. Therefore, a machine learning approach using a Naive Bayesian classification algorithm was applied to those gene sets as a representation of the information content of those genes for host response to active TB. It was confirmed that a small gene-set (as few as 6 genes or less) is also highly informative of the host response, with AUC or accuracy of over 90%. Furthermore, single-cell-type gene expression for monocytes, maybe together with granulocytes, provides as much information with current existing gene sets.

Several advantages of the Direct LS-TA assay can be summarised here: (1) no prior cell separation, enrichment, or sorting is required; (2) there is no requirement to obtain the cell counts per unit volume of each leukocyte cell-type; (3) it is applicable on widely available machines, like qPCR or dPCR machines and only few transcripts (e.g. for 4 genes) are quantified in each PB sample. This technique has broad potential because it can be measured at low cost.

The present study has limitations. We performed the analyses on gene expression datasets available from the Gene Expression Omnibus, so we derived the Direct Monocyte LS-TA values from microarray and RNA-seq intensity data rather than a dedicated qPCR assay. Validating these findings with real-world data would require a prospective study of febrile patients presenting to the emergency room.

## 5. Conclusion

Gene expression markers of monocytes obtained directly from WB samples using the Direct Monocyte LS-TA method enabled differentiation of active TB. Using *PSAP* as the monocyte informative reference gene (used as denominator in the RBB) together with the target gene *WARS1* (use as the numerator), the Direct LS-TA RBB revealed a significant activation of *WARS1* in monocytes in active TB patients and it was replicated across all independent WB datasets. Other additional monocyte informative target genes, i.e., *CALHM6, ATF3 and CXCL10* may be used to complement the *WARS1* gene. When two Direct Monocyte LS-TA biomarkers were used, a high AUC (up to 97%) could be obtained with a Naive Bayesian classifier in ROC analysis. As only the expression values of a few genes measured directly from PB are required, and no prior isolation of monocytes is needed, this method provides a simple and rapid method for analyzing peripheral blood, so that a febrile patient can be quickly differentiated and triaged.

### Ethics Declaration

The study used ONLY openly available human data that were originally located at Gene Expression Omnibus (GEO), maintained by the US National Institutes of Health.

### Consent to Publish declaration

Not applicable

### Availability of Data

Study data used in this paper are available from Gene Expression Omnibus (GEO), maintained by the US National Institutes of Health.

## Data Availability

https://www.ncbi.nlm.nih.gov/geo/

## Acknowledgement

The results described here and part of the manuscript have been filed and are pending IP protection (https://patents.google.com/patent/GB2629711A/en). This research is partially supported by the Research Grants Council of the Hong Kong Special Administrative Region, China (Project No.14104625), the Co-Funding Mechanism on Joint Laboratories with the CAS[JLFS/M-403/24], the HKSTP Incubation Programme and the HKSAR Government Innovation and Technology Fund (PsH/130/24).

## Declaration of generative AI and AI-assisted technologies in the writing process

The authors used Grammarly and Claude for improving English usage, spelling and translation during manuscript preparation. After using these tools, the authors reviewed and edited the content as needed and take full responsibility for the content of the publication.

## Author’s contribution

Conception and design of the study: NLT, KSL. Data acquisition: TKK, DH, MLT. Data analysis: NLT, TKK, MLT, DH, XW. Drafting the article: NLT, TKK, MLT. Revising the article: SLM, MH, CKL, GCL, PKC, DSH. All authors read and approved the manuscript.

