## Supplementary material for "Translating Whole-Blood Bulk Transcriptomics into a Monocyte Single-Cell-Type Transcript Abundance Assay (Direct LS-TA Bioassay) for Active Tuberculosis"

**Supplementary method**

**Brief description of criteria of identifying monocyte informative genes using the X50 criteria of differential TA between isolated monocytes and PB samples.**

Here, the cell-type of interest is monocytes.

First, we needed to identify monocyte informative genes. Most (≥50%) of gene transcripts of these informative genes in a cell‑mixture sample (for example, PBMCs) were produced by single cells (i.e., monocytes). In this study, expression data from the isolated monocyte sample and cell‑mixture sample (PBMCs) were used to determine which genes were monocyte informative genes.

Typically, monocytes make up 10%–30% of PBMCs by cell count. In this study, the cell count percentage of monocytes in PBMCs was set to 20%. When the proportional cell count was 20%, the expression of an informative gene in the isolated single cell sample needed to be 2.5 times higher than that in the cell‑mixture sample. The fold difference of such differential expression was designated as X50. In other words, when TA (expression level) of a gene in isolated monocytes is 2.5 times higher than in PBMC, the majority of mRNA transcript of this gene in PBMC are produced by monocytes. The concept can be visualised in an ICEBERG plot, when the fold difference of differential expression between isolated monocytes and PB are plotted in the Y axis (Supp. Figure 1). Only those genes with Y axis values >2.5 folds are potential monocyte informative genes. In this analogy, Genes with lesser fold difference are not further considered as if they are the part of ICEBERG below the sea level and cannot be seen.

As it has been demonstrated previously, the general formulation of the criteria X50 is

X50 = 1/(2P)

X is the fold difference of TA of the selected gene in isolated monocytes compared to TA in PB,

X50 is the fold difference of TA of the selected gene in isolated monocytes compared to TA in PB when 50% of the transcript of that gene is produced solely by monocytes,

P is the proportional cell count of monocytes

The monocyte-informative gene lists were defined previously using GSE138746[1] which contained paired samples of PBMCs and isolated monocytes from the same different individuals.

As PBMC is not a common PB sample collected in the clinic, we extended this approach to whole blood by excluding monocyte-informative genes that are also expressed in the granulocytes (or Neutrophils).The GSE107011 dataset [2] was used to compare the gene expression in both granulocytes and monocytes.

**Supplementary Figure**

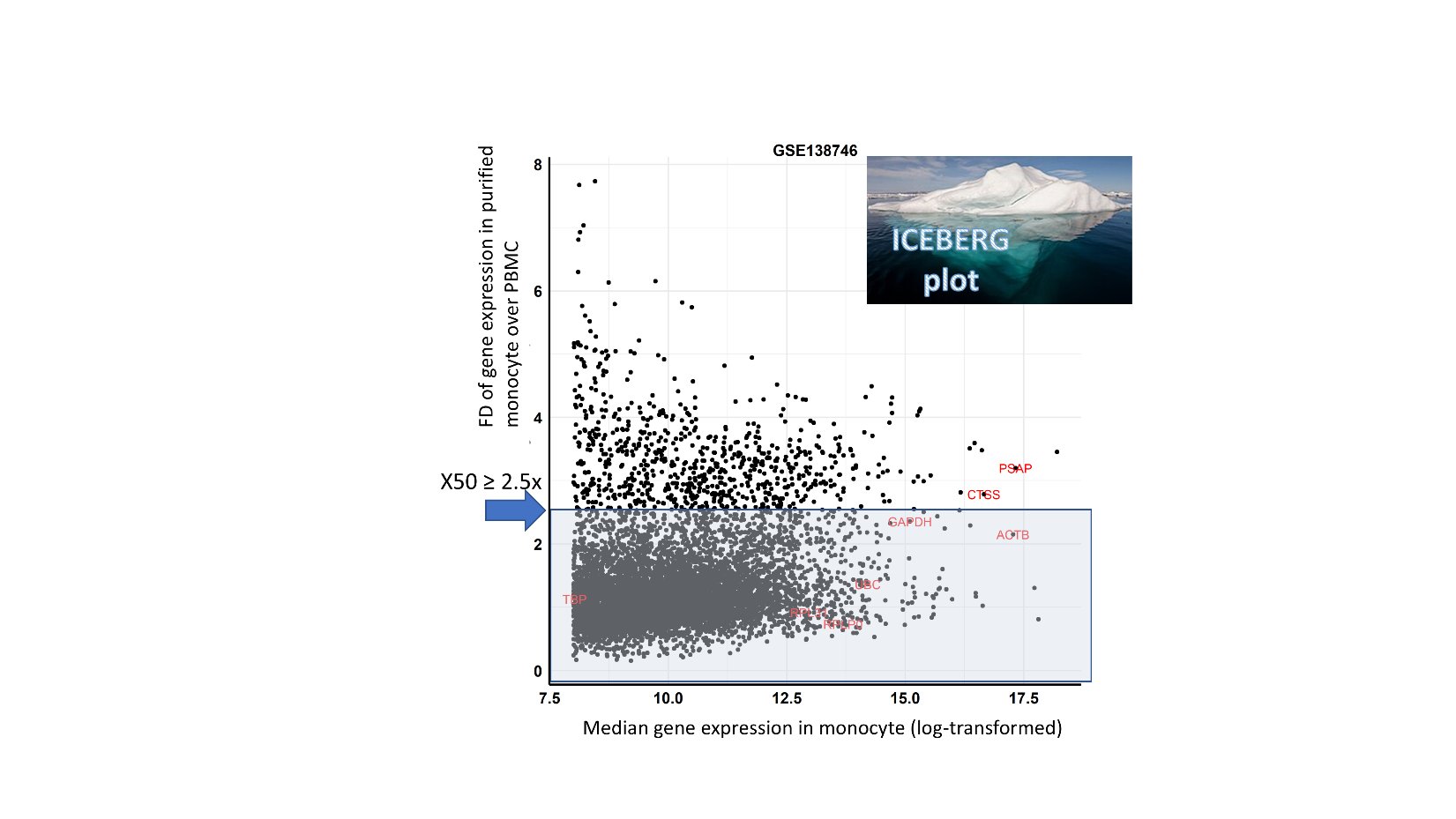

**Supplementary Figure 1. An ICERBERG plot showing genes expressed in monocytes and PBMC to shortlist monocyte informative genes. The scatter plot shows the expression fold difference (FD) of genes between isolated monocytes and the corresponding PBMC sample (values on the y-axis, units as folds). Genes with FD exceeding the X50 threshold of 2.5x are candidate monocyte informative genes as they are predominantly produced by monocytes in PB. The x-axis shows the expression level in monocytes as log normalised counts. Data source is GSE138746 (adapted from ref [3]**).

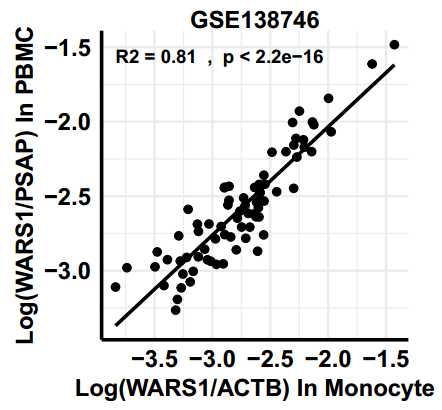

**Supplementary Figure 2. The correlation between the Direct Monocyte LS-TA biomarker (*WARS1/PSAP*) measured directly in PB samples and expression level of *WARS1* in isolated and purified monocytes (adapted from ref[3]).**

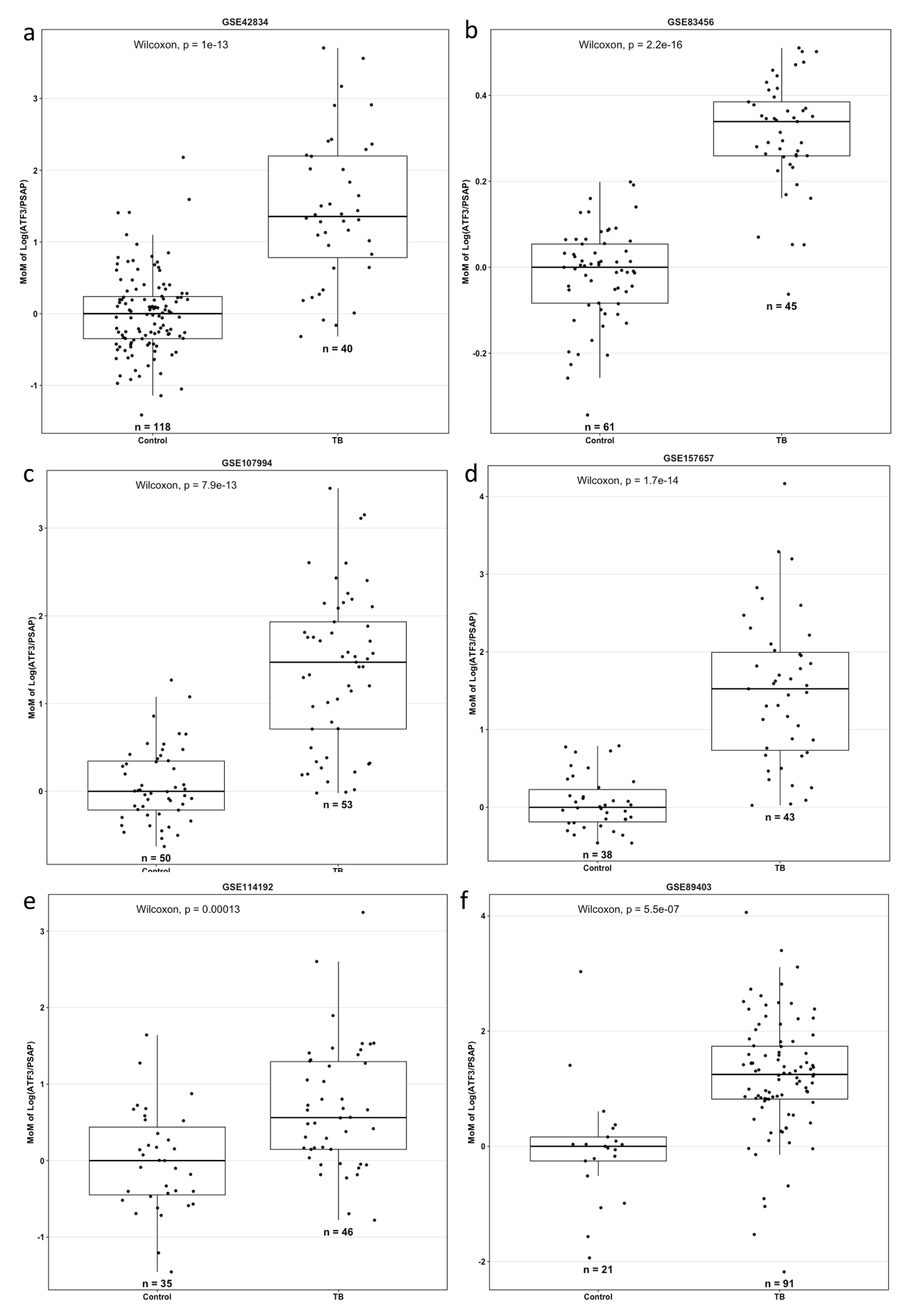
**Supplementary Figure 3. Analysis of the MoM of the Direct LS-TA , *ATF3/PSAP,* in the control group and the active TB group in datasets: (a)GSE42834, (b) GSE83456, (c) GSE107994, (d) GSE157657, (e) GSE114192 and (f) GSE89403.**

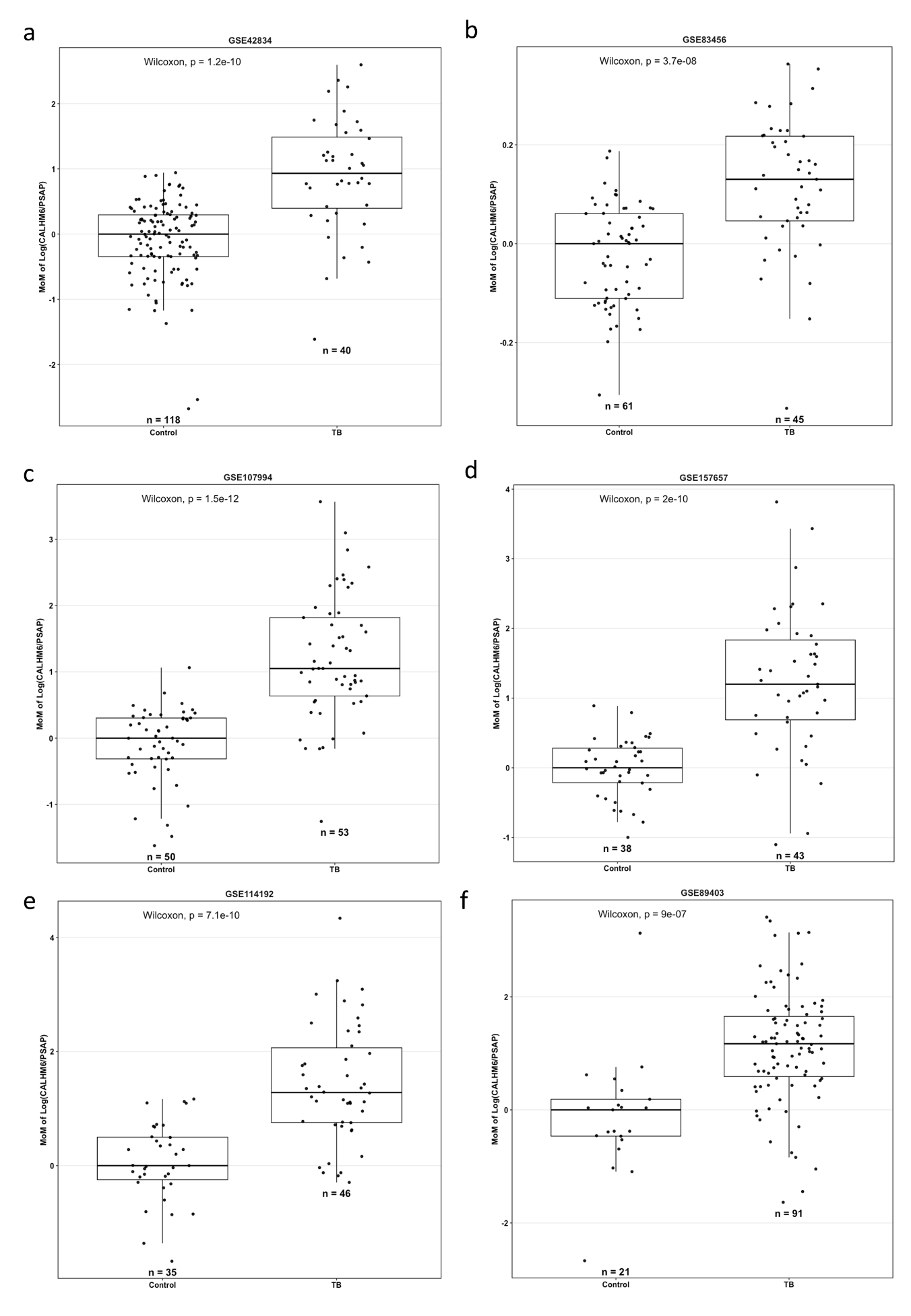
**Supplementary Figure 4. Analysis of the MoM of the Direct LS-TA , *CALHM6/PSAP,* in the control group and the active TB group in datasets: (a)GSE42834, (b) GSE83456, (c) GSE107994, (d) GSE157657, (e) GSE114192 and (f) GSE89403.**

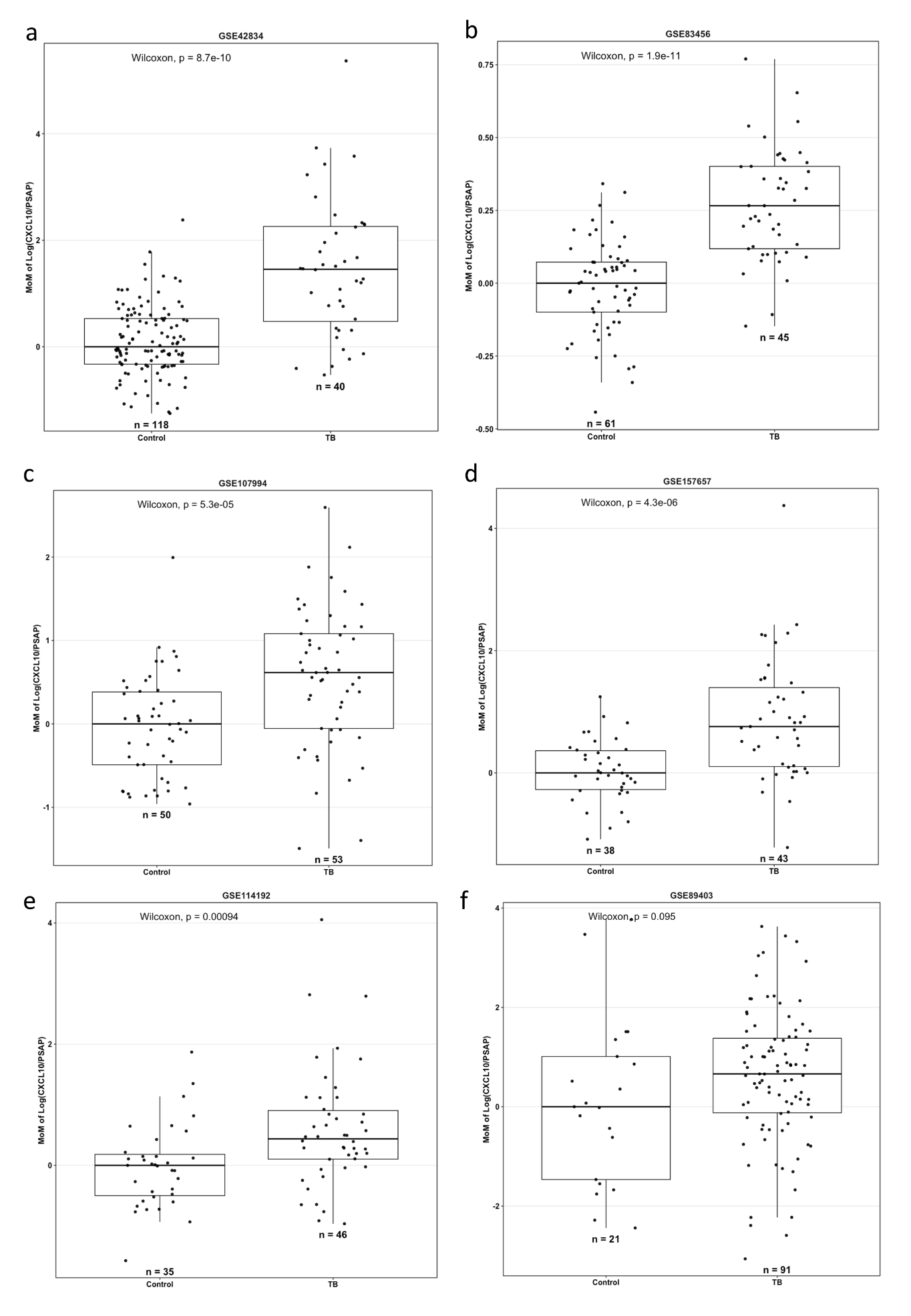
**Supplementary Figure 5. Analysis of the MoM of the Direct LS-TA , *CXCL10/PSAP,* in the control group and the active TB group in datasets: (a)GSE42834, (b) GSE83456, (c) GSE107994, (d) GSE157657, (e) GSE114192 and (f) GSE89403.**

| Signature/RBB | Genes | Reference |
| --- | --- | --- |
| PennNich_6 | *GBP2, FCGR1B, SERPING1, TUBGCP6, TRMT2A, SDR39U1* | [4] |
| Blankley_5 | *AIM2, BATF2, FCGR1B, HP, TLR5* | [5] |
| Suliman_4 | *GAS6, SEPTIN4, CD1C, BLK* | [6] |
| Lee_4 | *INTS13, DHX29, NEMF, PTPRC* | [7] |
| Maertzdorf_4 | *GBP1, ID3, IFITM3, P2RY14* | [8] |
| Sweeney_3 | *GBP5, DUSP3, KLF2* | [9] |
| Roe_3 | *BATF2, GBP5, SCARF1* | [10] |
| Jacobsen_3 | *LTF, FCGR1A, RAB33A* | [11] |
| Kaul_3 | *FCGR1B, GBP1, GBP5* | [12] |
| Francisco_2 | *GBP5, KLF2* | [13] |
| DIRECT LS-TA_3 | *WARS1/PSAP, CALHM6/PSAP, ATF3/PSAP* | NA |
| DIRECT LS-TA_2 | *WARS1/PSAP, FCGR1A/SRGN* | NA |

**Supplementary Table 1. List of genes in gene signature/RBB used in WEKA analysis.**
